# Prospective local validation and threshold calibration of an AI model for intracranial haemorrhage detection on head CT in Nepal: a diagnostic accuracy study with offline, clinician-blinded inference

**DOI:** 10.64898/2026.11.29.26369251

**Authors:** Lochan Shrestha, Dinesh Maharjan, Vandana Mourya, Huma Subhani

**Affiliations:** Department of Radiology and Imaging, Patan Academy of Health Sciences (PAHS), Lalitpur, Nepal; Research Unit, Patan Academy of Health Sciences (PAHS), Lalitpur, Nepal

## Abstract

Artificial intelligence models that detect intracranial haemorrhage on computed tomography perform well on their development data. Few have been tested prospectively in hospitals in low- and middle-income countries. We validated a locked deep learning model (EfficientNet-B4, trained on a large public dataset), with locally set decision thresholds, at a Nepali tertiary hospital, running it offline with outputs hidden from clinicians.

Between 25 September and 31 October 2026, we enrolled consecutive emergency patients aged 16 or older who were triaged red and had a non-contrast head scan. The consultant radiologist report was the reference standard. Half the studies set decision thresholds for the four haemorrhage types with enough cases; the other half, sealed, was tested once. Of 209 screened studies, 196 were included, and 63 (32%) showed haemorrhage.

On the 98-study test set, the area under the receiver operating characteristic curve for any haemorrhage was 0.68 (95% confidence interval 0.55–0.79), with sensitivity 55%, specificity 81% and negative predictive value 79%. Subdural haemorrhage had the highest area (0.87, 0.74– 0.97; 8 positives), but only 0.65 on the calibration half. For the other four subtypes, confidence intervals included chance. Performance was below the model’s earlier external validation on an Indian dataset (mean area 0.66 versus 0.73). Probabilities were poorly calibrated. Youden thresholds exceeded our false-positive limit; post hoc thresholds capping false positives met it, but sensitivity stayed 55%. Two radiologists judged 35% and 48% of explanation heatmaps plausible (weighted kappa 0.46), rarely for subdural or subarachnoid predictions. Pre-test checks found three pipeline errors, including a window-channel swap inherited from the training code. Local threshold calibration did not make the model safe for triage or for ruling out haemorrhage, although an unconfirmed subdural signal remained. Hospitals in low-resource settings should validate such tools locally, with sealed test data and pre-specified governance criteria, before clinical use.

**Author summary:** Computer programs that read brain scans could help hospitals with few radiologists spot bleeding inside the skull. Most of these programs, however, are built and tested on scans from wealthy countries. We wanted to know whether one such program, which our group had trained on a large public dataset, would work at our hospital in Nepal.

After enrolment ended, we ran it on 196 stored emergency head scans, without showing its results to doctors, and compared its answers with the radiologists’ reports. We first used half of the scans to adjust its decision cut-offs to our hospital, then tested it once on the other half.

The program missed nearly half of the bleeds and raised false alarms on about one in five normal scans, so it is not safe for sorting or ruling out patients. It looked better for subdural haemorrhage, one important type of bleed, but only eight such cases were tested. Two radiologists checked where the program was “looking”, and it often pointed to the wrong place. Checks made along the way caught three technical errors that would have distorted the results. In our view, hospitals should test such tools on their own patients before trusting them.

## Introduction

Intracranial haemorrhage (ICH) is a time-critical diagnosis, and non-contrast CT of the head is the first-line test in the emergency department [1]. Many hospitals in low- and middle-income countries (LMICs) face major shortages of imaging equipment and radiology workforce [2]. At our centre, after-hours studies can wait for a formal report while the patient is managed on a provisional read.

Large public datasets, such as the Radiological Society of North America (RSNA) 2019 challenge data [3], have accelerated deep learning for ICH detection. Reported accuracy is high: areas under the receiver operating characteristic curve (AUCs) of 0.92–0.94 in the study that introduced the CQ500 dataset [4], and a pooled AUC of 0.96 across 58 studies in a 2025 meta-analysis [5]. These figures often fall when a model moves to a new hospital, scanner or population. Models can learn site-specific shortcuts that do not transfer [6], and in a review of 86 externally validated radiology algorithms, 81% performed worse on external data and 24% substantially worse [7]. A decision threshold set at one site need not hold at another.

Our group previously developed an EfficientNet-B4 multi-label model on RSNA 2019 (internal macro AUC 0.983) and validated it externally on CQ500, where macro AUC fell to 0.728 and fixed thresholds transferred poorly [8]. We suspected at the time that a JPEG-versus-DICOM difference between training and deployment images contributed. That work suggested that development metrics are a poor guide to performance at a new site, and that decision thresholds, at minimum, need to be set locally.

Most published evaluations of ICH models are retrospective, and few have tested a model within a clinical pathway [5,9]. Prospective evidence from South Asian and other LMIC hospitals, where scanners, protocols and referral patterns differ from the datasets the models were built on, is scarce.

This study aimed to validate and locally calibrate the locked EfficientNet-B4 model on prospectively collected emergency head CT at Patan Academy of Health Sciences (PAHS), Nepal, using offline inference after enrolment closed, with outputs withheld from clinicians. Its intended use is as an automated aid that flags suspected ICH for prioritised radiologist review, particularly for after-hours emergency presentations; radiologists remain the decision-makers. The specific objectives were to:

1. Derive per-class decision thresholds with the Youden index on a local calibration split.
2. Measure post-calibration sensitivity, specificity, positive and negative predictive values (PPV, NPV) with bootstrap 95% confidence intervals (CIs) on an independent test split.
3. Compare local AUCs with the prior CQ500 validation.
4. Assess the anatomical plausibility of Grad-CAM heatmaps through blinded review by two radiologists.
5. Report according to TRIPOD+AI [10] and STARD 2015 [11].

## Materials and methods

### Study design and setting

This was a single-centre, prospective, observational diagnostic accuracy study at the Department of Radiology and Imaging, PAHS, Lalitpur, Nepal. It is reported according to STARD 2015 and TRIPOD+AI [10,11]. Inference was offline and clinician-blinded: enrolment and data collection were prospective, but the model was run once on the stored studies after enrolment closed, its outputs were never available to clinicians, and it did not influence care. The PAHS Institutional Review Committee approved the protocol (No. drs2609252308, expedited review, 25 September 2026) and waived consent, because only de-identified data were used and there was no patient contact. The study was not prospectively registered; the approved protocol is available from the corresponding author. The index model was developed by the first author’s group [8]; to limit bias from that overlap, the checkpoint and thresholds were locked by hash before the test split was opened. Patients and the public were not involved in the design or conduct of the study.

### Participants

We enrolled consecutive emergency department patients triaged red (highest acuity) who underwent non-contrast head CT, identified by daily query of the picture archiving and communication system (PACS) between 25 September and 31 October 2026. Inclusion criteria were:

- red triage category in the emergency department, with non-contrast head CT performed on the PAHS scanner
- patient aged 16 years or older
- an opt-out registry check showing no opt-out

Exclusion criteria were:

- contrast-enhanced CT
- studies imported from another institution
- a repeat study of an already-enrolled patient
- prior craniectomy or metallic hardware causing artefact in more than 30% of slices

All studies were acquired on a Philips Ingenuity CT scanner as a single 5 mm axial series (120 kVp, UB reconstruction kernel in every study, 512 × 512 matrix; reconstructed field of view 250 mm in 139 of 196 studies, range 193–415 mm). Enrolment was limited to red-triaged patients because this group was expected to give a higher concentration of haemorrhage cases.

Unconscious patients were included, because excluding them would bias the sample.

### De-identification

DICOM studies were de-identified on hospital hardware according to the DICOM PS3.15 Annex E Basic Application Level Confidentiality Profile [12]:

- direct identifiers, institution and device details, all private tags and all dates were removed
- all instance unique identifiers (UIDs) were reissued
- each study was assigned a sequential pseudonym (PAHS-ICH-NNNN)

Only original, primary axial CT images were kept. DICOMDIR files and seven Philips bookmark secondary captures with burned-in annotation were discarded. Every output file was re-read and screened for the patient ID and name tokens from its source header. All 7,656 slices passed. Identified data stayed on the PAHS network. No pixel-level cleaning or facial defacing was applied to the images analysed internally; defacing will be done before any image release.

### Reference standard

The reference standard was the formal report of the consultant radiologist, pre-specified because it is the clinical diagnosis on which care is based and is available for every study. Reports were issued in routine care from the same CT examination that the model scored, so there was no interval or intervening treatment between index test and reference standard. Reporting radiologists had the usual clinical information but never saw model outputs, and the model received images only. Two consultant radiologists (DM, VM) independently extracted six binary labels from each report, blinded to model output and to each other: any ICH, epidural, intraparenchymal, intraventricular, subarachnoid and subdural. Agreement was measured with Cohen’s κ [13], which here measures agreement in transcribing the report, not in reading the images, and disagreements were to be resolved by consensus.

### Index test

The index test was an EfficientNet-B4 [14] multi-label classifier, implemented in timm [15], with a dropout-plus-linear six-output head. It was trained on RSNA 2019 by the parent study, and the epoch-6 checkpoint was locked (internal validation macro AUC 0.9837; SHA-256 cryptographic hash recorded). There was no retraining or fine-tuning. The parent model was trained with a class-weighted binary cross-entropy loss (a positive-class weight of N / (6 × number of positives) for each class, computed on the training split), which can shift predicted probabilities away from observed frequencies. Preprocessing for each slice was:

1. Conversion to Hounsfield units (HU).
2. Three-window encoding: bone (window level/width 400/1800 HU), subdural (40/130) and brain (40/80), stored as the three colour channels 0–2 of the input image.
3. Resizing to 256 × 256 with area interpolation.
4. ImageNet normalisation.

Slice-level sigmoid probabilities were averaged to give one probability per class per study. Unlike in training, slices were not JPEG-compressed, as the protocol specifies. Slice-mean aggregation was specified in the protocol and was not varied.

### Data split, calibration and evaluation

After labelling, the dataset was locked and split 50/50 at patient level, stratified by any-ICH status (random seed 2026). Per-class thresholds were derived on the calibration split only, using the Youden index [16] (maximum of sensitivity + specificity − 1). This selects a decision threshold; it does not recalibrate the predicted probabilities, and it weights false negatives and false positives equally. Subtypes with fewer than 10 calibration positives kept a 0.5 default and were reported as exploratory. Thresholds were saved and their SHA-256 hash recorded before the test split was accessed. Alerts were to be judged against governance criteria set by the study team before enrolment as part of the pipeline’s safety design, outside the IRC-approved protocol: withdrawal if the false-positive rate exceeded 15% or the PPV fell below 30%. The test split was then evaluated once, reporting for each class:

- AUC, sensitivity, specificity, PPV, NPV and F1
- 95% CIs from 2,000 percentile bootstrap iterations, resampling studies within reference-positive and reference-negative strata (seed 42) [17]; where no study crossed the threshold, exact Clopper–Pearson intervals
- the Brier score [18], with 10-bin reliability diagrams; calibration-in-the-large (a logistic model with the logit of the predicted probability as an offset) and calibration slope (the logit as the only covariate), with Wald 95% CIs, and thresholds chosen on the calibration split to cap the false-positive rate at 15%, were added post hoc, after the primary analysis

Test AUCs were compared with the parent study’s CQ500 external validation, which used 473 of the 491 published CQ500 scans; 18 were excluded only because their DICOM folders were absent from the publicly hosted copy [4,8]. The CQ500 predictions came from the parent study’s own preprocessing, with JPEG-compressed inputs, so the comparison is between the two deployed pipelines rather than identical preprocessing. The six class comparisons were not adjusted for multiplicity and are exploratory. The 95% CI for each difference came from 2,000 independent stratified bootstrap resamples of both datasets (seed 42) [17]. No index test or reference standard result was indeterminate, and every included study had a model output and complete consensus labels. Mechanism of injury could not be found in the records for 4 patients (Table 1).

**Table 1.**
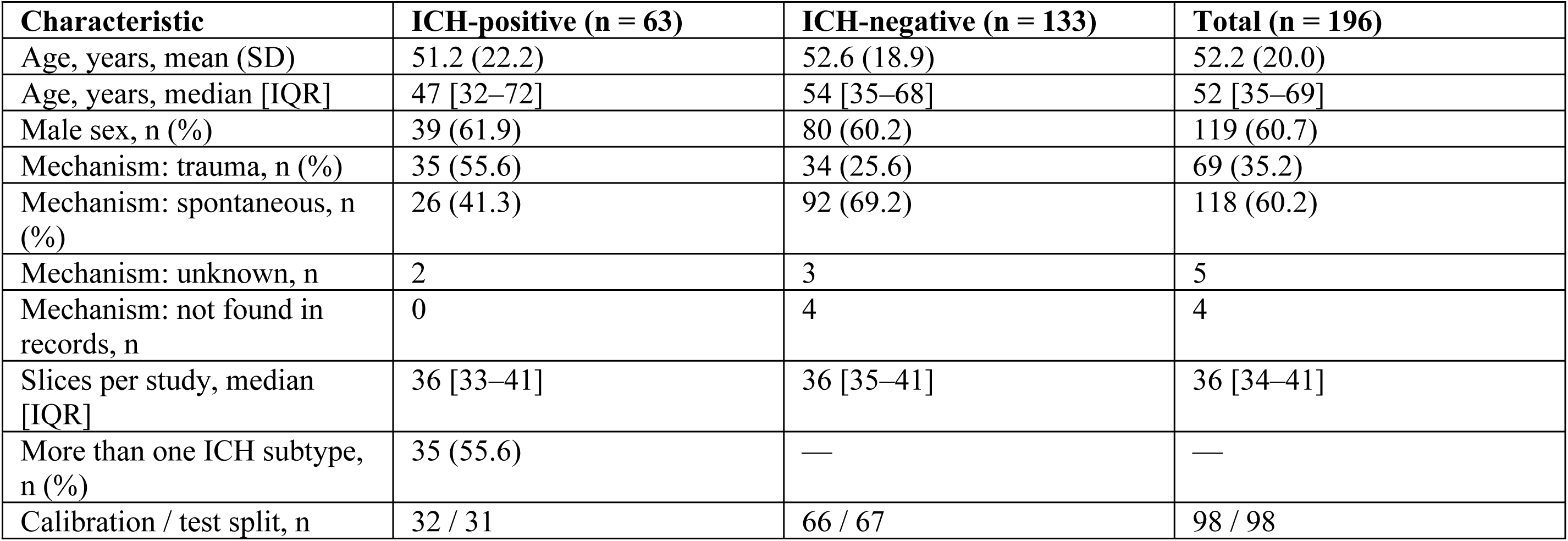
Baseline characteristics (n = 196)

| **Characteristic** | **ICH-positive (n = 63)** | **ICH-negative (n = 133)** | **Total (n = 196)** |
|---|---|---|---|
| Age, years, mean (SD) | 51.2 (22.2) | 52.6 (18.9) | 52.2 (20.0) |
| Age, years, median [IQR] | 47 [32–72] | 54 [35–68] | 52 [35–69] |
| Male sex, n (%) | 39 (61.9) | 80 (60.2) | 119 (60.7) |
| Mechanism: trauma, n (%) | 35 (55.6) | 34 (25.6) | 69 (35.2) |
| Mechanism: spontaneous, n (%) | 26 (41.3) | 92 (69.2) | 118 (60.2) |
| Mechanism: unknown, n | 2 | 3 | 5 |
| Mechanism: not found in records, n | 0 | 4 | 4 |
| Slices per study, median [IQR] | 36 [33–41] | 36 [35–41] | 36 [34–41] |
| More than one ICH subtype, n (%) | 35 (55.6) | — | — |
| Calibration / test split, n | 32 / 31 | 66 / 67 | 98 / 98 |

### Explainability

Grad-CAM [19] heatmaps were generated from the final convolutional layer for the three highest-probability slices of each positive prediction in the test split. Maps were restricted to an automatically derived head mask (HU > −500, largest connected component, holes filled), because unmasked maps showed a fixed activation outside the head (S1 Fig); the mask was therefore added after test-split maps had been seen, and this analysis is exploratory. They were then min–max normalised within the mask and shown beside the unannotated slice. Two radiologists, blinded to probabilities, labels and each other, but told the predicted class, rated each prediction, using its three heatmaps, on the pre-specified three-point scale. The protocol named the categories; their operational definitions were written before rating began and given to both raters. Plausible: the heatmap maximum lies on the haemorrhage, or on the expected compartment for that class. Partially plausible: the heatmap overlaps the haemorrhage or compartment but is diffuse, displaced, or also strongly highlights unrelated regions. Implausible: the heatmap highlights unrelated regions (for example normal parenchyma, bone or skull base), or no haemorrhage is visible on the slices shown. Raters also recorded which of the three ranked images (1–3) their rating was based on. Agreement was assessed with unweighted and linearly weighted Cohen’s κ, with 95% CIs from 2,000 bootstrap resamples of whole studies, keeping each study’s predictions together (seed 42). The examples in Fig 3 were chosen by a fixed rule: for each rating, the true-positive prediction that both raters agreed on with the highest model probability, shown at image rank 1.

### Protocol deviations and pipeline corrections

Three corrections were made before the test split was accessed:

1. **Channel order:** the first inference run fed the windows as brain/subdural/bone. The parent model had actually been trained on bone/subdural/brain, because its training pipeline wrote and then read the images with OpenCV and converted BGR to RGB. The order was corrected and inference and calibration were repeated; the first run is archived.
2. **Checkpoint loading:** the loader was adapted to the parent checkpoint’s format.
3. **De-identification:** the module was replaced to read the scanner’s extension-less files and to keep the pre-assigned study IDs.

The channel error was detected from near-chance calibration-split AUCs and confirmed by reading the parent training code, so calibration-split labels informed that correction (S1 Text). Calibration-split results are therefore conditional on it; the test split remains the independent estimate. No test-split images, scores or labels were accessed until the complete pipeline and the thresholds were locked on 31 October 2026. The Grad-CAM head mask was added afterwards, when unmasked test-split heatmaps were first inspected and before rating began; it changed only the display, not any score or threshold.

### Exploratory JPEG recompression analysis

This analysis was not in the approved protocol. Its plan was written and fingerprinted (SHA-256) before it was run (S2 Text). It asked whether reproducing the parent model’s training image format at inference changes discrimination. On the calibration split only (n = 98), inference was repeated with the parent training pipeline: 8-bit windows, JPEG encoding at quality 95, decoding with OpenCV and BGR-to-RGB conversion. The primary outcome was the paired difference in any-ICH AUC against the protocol (full-precision) run, with a 95% CI from 2,000 paired stratified bootstrap resamples (seed 42). The test split was not used, and no threshold or primary result was changed.

### Sample size

The protocol target was 150–200 studies, including a 15% attrition allowance. With 100 test studies, prevalence 40% and AUC 0.83, the 95% CI half-width for any-ICH AUC would be 0.087 (Hanley–McNeil [20]); with 85 test studies it would be 0.094. The achieved half-width was wider, about 0.12, because both prevalence and AUC were lower than assumed.

### Use of AI tools

Claude (Anthropic; accessed through claude.ai, October–November 2026) was used to write and debug the analysis code, run secondary statistics, check references against PubMed and DOI records, and draft the manuscript and edit it for language and clarity. It was not used to label studies, rate heatmaps or make clinical judgements. The authors verified all outputs: de-identified files were re-screened for identifiers, statistics were recomputed from the saved data files, and every reference and reported number was checked. The authors take full responsibility for the content.

## Results

### Participants

Of 209 screened studies, 13 were excluded: 7 patients younger than 16, 4 duplicate studies and 2 with hardware artefact (Fig 1). The remaining 196 studies were de-identified, labelled, scored and split into 98 calibration and 98 test studies. No study was lost after enrolment, and no adverse events occurred, because the model used existing images only.

**Fig 1.**
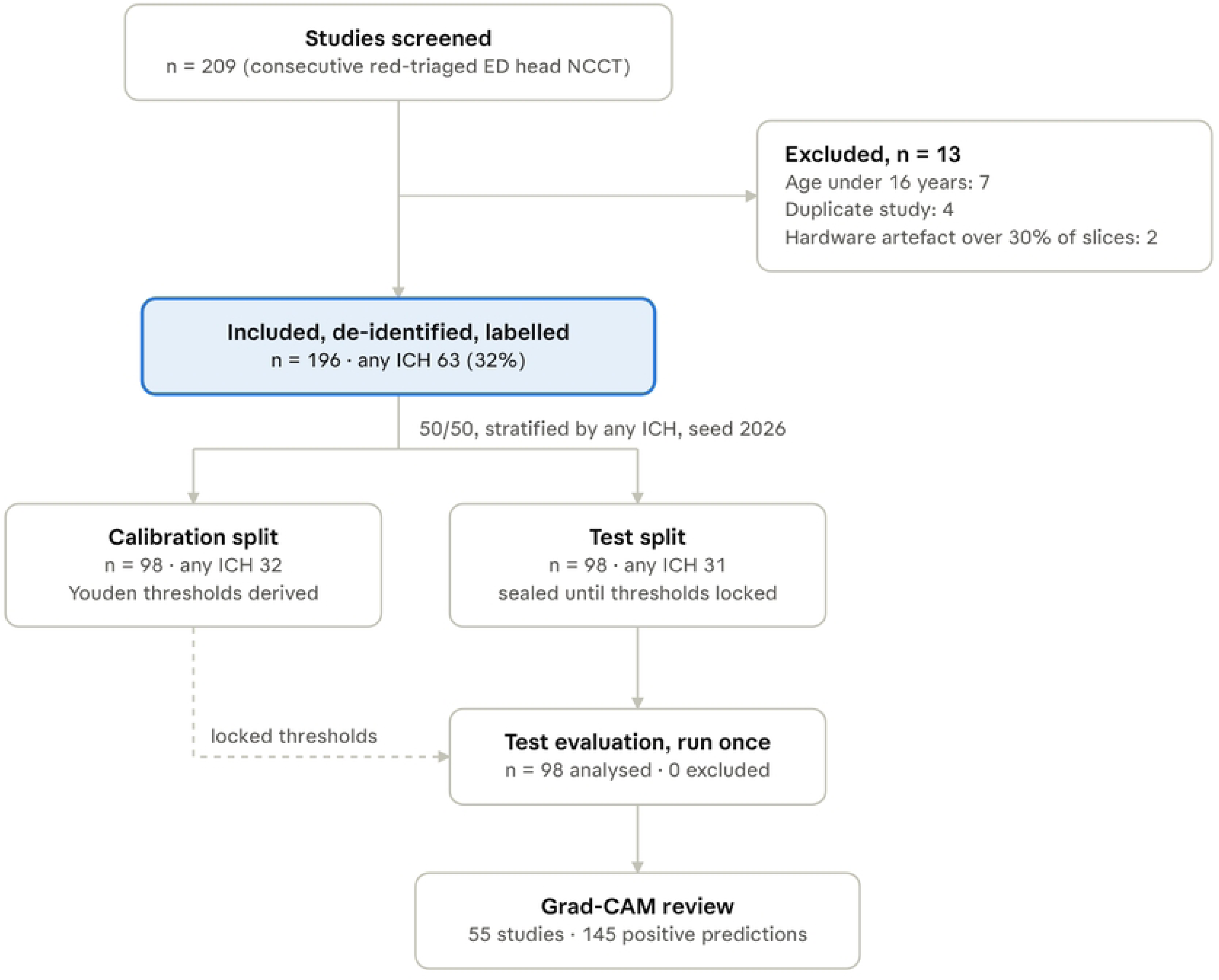
STARD participant flow. Thirteen screened studies were excluded before de-identification, and all 196 included studies were analysed. The test split was opened once, after the calibration-split thresholds were locked.

Mean age was 52.2 years (SD 20.0, range 16–96), and 119 patients (60.7%) were male (Table 1). ICH was present in 63 studies (32.1%), below the 40% assumed for sample size. Trauma accounted for 35 of 63 ICH-positive studies (55.6%) but only 34 of 133 negative ones (25.6%). Of the 63 positive studies, 35 (55.6%) had more than one subtype.

Subtype counts across all 196 studies were intraparenchymal 42, subarachnoid 26, subdural 23, epidural 13 and intraventricular 10. Because the split was stratified only by any-ICH, subtypes were divided unevenly between the halves. For example, subarachnoid had 17 calibration and 9 test positives, and intraventricular 3 and 7.

Two studies (PAHS-ICH-0163 and -0169) shared a patient ID and accession number in their DICOM headers but had different names, ages and CT numbers. This was traced to a registration error at the scanner, and both were retained as separate patients. Both were in the calibration split, so the test split was unaffected.

### Reference standard agreement

The two readers agreed on every label for all 196 studies (κ = 1.00 for every subtype), so no consensus review was needed.

### Threshold calibration

Youden thresholds on the calibration split were 0.099 for any ICH, 0.042 for intraparenchymal, 0.027 for subdural and 0.009 for subarachnoid haemorrhage (Table 2).

**Table 2.** Youden thresholds derived on the calibration split (n = 98)

| **Subtype** | **Positives (cal.)** | **Threshold** | **Youden J** | **Calibration-split AUC** |
|---|---|---|---|---|
| Any ICH | 32 | 0.0994 | 0.411 | 0.685 |
| Intraparenchymal | 23 | 0.0418 | 0.335 | 0.631 |
| Subarachnoid | 17 | 0.0094 | 0.267 | 0.604 |
| Subdural | 15 | 0.0266 | 0.329 | 0.649 |
| Epidural† | 5 | 0.5 (default) | — | 0.561 |
| Intraventricular† | 3 | 0.5 (default) | — | 0.740 |

Youden J = sensitivity + specificity − 1. † Fewer than 10 calibration positives: default threshold retained, exploratory. Thresholds file SHA-256 86662cf4…6030c7c6, recorded before test-split access.

Epidural (5 calibration positives) and intraventricular (3) kept the 0.5 default. Calibration-split AUCs were any ICH 0.685, subdural 0.649, intraparenchymal 0.631 and subarachnoid 0.604. Averaging over all slices compressed the study-level probabilities: the maximum any-ICH probability across the cohort was 0.65, and no study reached 0.5 for epidural or intraventricular.

### Test-split performance

Any-ICH detection had an AUC of 0.679 (95% CI 0.546–0.791). Sensitivity was 0.548 (0.387–0.710), specificity 0.806 (0.701–0.896), PPV 0.567 and NPV 0.794 (Table 3).

**Table 3.** Test-split performance (n = 98), 95% CI from 2,000 stratified bootstrap iterations.

| **Subtype** | **n+** | **TP / FP / FN / TN** | **AUC (95% CI)** | **Sensitivity (95% CI)** | **Specificity (95% CI)** | **PPV (95% CI)** | **NPV (95% CI)** | **F1 (95% CI)** | **Brier** |
|---|---|---|---|---|---|---|---|---|---|
| Any ICH | 31 | 17 / 13 / 14 / 54 | 0.679 (0.546–0.791) | 0.548 (0.387–0.710) | 0.806 (0.701–0.896) | 0.567 (0.419–0.720) | 0.794 (0.729–0.862) | 0.557 (0.407–0.688) | 0.222 |
| Subdural | 8 | 7 / 33 / 1 / 57 | 0.871 (0.735–0.972) | 0.875 (0.625–1.000) | 0.633 (0.533–0.733) | 0.175 (0.122–0.235) | 0.983 (0.947–1.000) | 0.292 (0.205–0.381) | 0.056 |
| Subarachnoid | 9 | 6 / 39 / 3 / 50 | 0.654 (0.431–0.850) | 0.667 (0.333–0.889) | 0.562 (0.461–0.663) | 0.133 (0.071–0.190) | 0.943 (0.891–0.983) | 0.222 (0.119–0.314) | 0.079 |
| Intraparenchymal | 19 | 9 / 21 / 10 / 58 | 0.611 (0.442–0.779) | 0.474 (0.263–0.684) | 0.734 (0.646–0.835) | 0.300 (0.179–0.444) | 0.853 (0.800–0.913) | 0.367 (0.208–0.528) | 0.161 |
| Epidural† | 8 | 0 / 0 / 8 / 90 | 0.596 (0.353–0.817) | 0 (0–0.369)‡ | 1.000 (0.960–1.000)‡ | NA | 0.918 (0.845–0.964)‡ | 0 | 0.077 |
| Intraventricular† | 7 | 0 / 0 / 7 / 91 | 0.575 (0.372–0.802) | 0 (0–0.410)‡ | 1.000 (0.960–1.000)‡ | NA | 0.929 (0.858–0.971)‡ | 0 | 0.068 |

† Fewer than 10 calibration positives: 0.5 default threshold retained (exploratory). TP / FP / FN / TN: true positives, false positives, false negatives and true negatives at the locked threshold (cross-tabulation against the reference standard). ‡ No study crossed the threshold, so bootstrap intervals collapse to a single point; exact Clopper–Pearson intervals are shown instead. NA: no positive predictions.

Subdural haemorrhage discriminated best, with AUC 0.871 (0.735–0.972), sensitivity 0.875 and NPV 0.983, although PPV was 0.175. For intraparenchymal (0.611), subarachnoid (0.654), epidural (0.596) and intraventricular (0.575), the AUC confidence intervals all included 0.5.

Epidural and intraventricular had no positive predictions at the 0.5 default, giving sensitivity 0. Macro AUC was 0.664.

### Comparison with CQ500

Test AUCs were lower than on CQ500 for five of six classes (Table 4).

**Table 4.** Test-split AUC compared with prior CQ500 external validation.

| **Subtype** | **CQ500 AUC (95% CI), n = 473** | **PAHS AUC (95% CI), n = 98** | **Difference (95% CI)** |
|---|---|---|---|
| Any ICH | 0.730 (0.677–0.780) | 0.679 (0.546–0.791) | −0.051 (−0.184 to +0.080) |
| Epidural | 0.677 (0.496–0.858) | 0.596 (0.353–0.817) | −0.081 (−0.394 to +0.194) |
| Intraparenchymal | 0.710 (0.651–0.765) | 0.611 (0.442–0.779) | −0.099 (−0.275 to +0.062) |
| Intraventricular | 0.808 (0.691–0.904) | 0.575 (0.372–0.802) | −0.233 (−0.469 to +0.002) |
| Subarachnoid | 0.765 (0.685–0.833) | 0.654 (0.431–0.850) | −0.110 (−0.342 to +0.116) |
| Subdural | 0.676 (0.570–0.768) | 0.871 (0.735–0.972) | **+0.195 (+0.034 to +0.342)** |
| Macro | 0.728 (0.673–0.781) | 0.664 (0.587–0.738) | −0.063 (−0.152 to +0.022) |

CQ500 values were recomputed from the parent study's saved study-level probabilities (eva\_results, GitHub). Difference CIs from 2,000 independent stratified bootstrap resamples of each dataset (seed 42). Differences were computed from unrounded AUCs.

The bootstrap 95% CI for the difference included zero for every class except subdural, which improved by +0.195 (+0.034 to +0.342). The intraventricular drop, −0.233 (−0.469 to +0.002), narrowly included zero, as did the macro difference, −0.063 (−0.152 to +0.022).

Macro AUC was 0.664 (95% CI 0.587–0.738) here against 0.728 on CQ500.

### Probability calibration and governance thresholds

For any ICH, intraparenchymal, epidural and intraventricular, the Brier score was no better than always predicting the test-split prevalence. For any ICH, it was 0.222 against 0.216 for prevalence alone. Subarachnoid (0.079 vs 0.083) and subdural (0.056 vs 0.075) beat that baseline. Reliability diagrams for all six classes are shown in Fig 2. For any ICH, calibration-in-the-large was 1.92 (95% CI 1.36–2.48): the mean predicted probability was 0.12 against a prevalence of 0.32, a systematic underestimate. The calibration slope was 0.32 (0.09–0.55).

**Fig 2.**
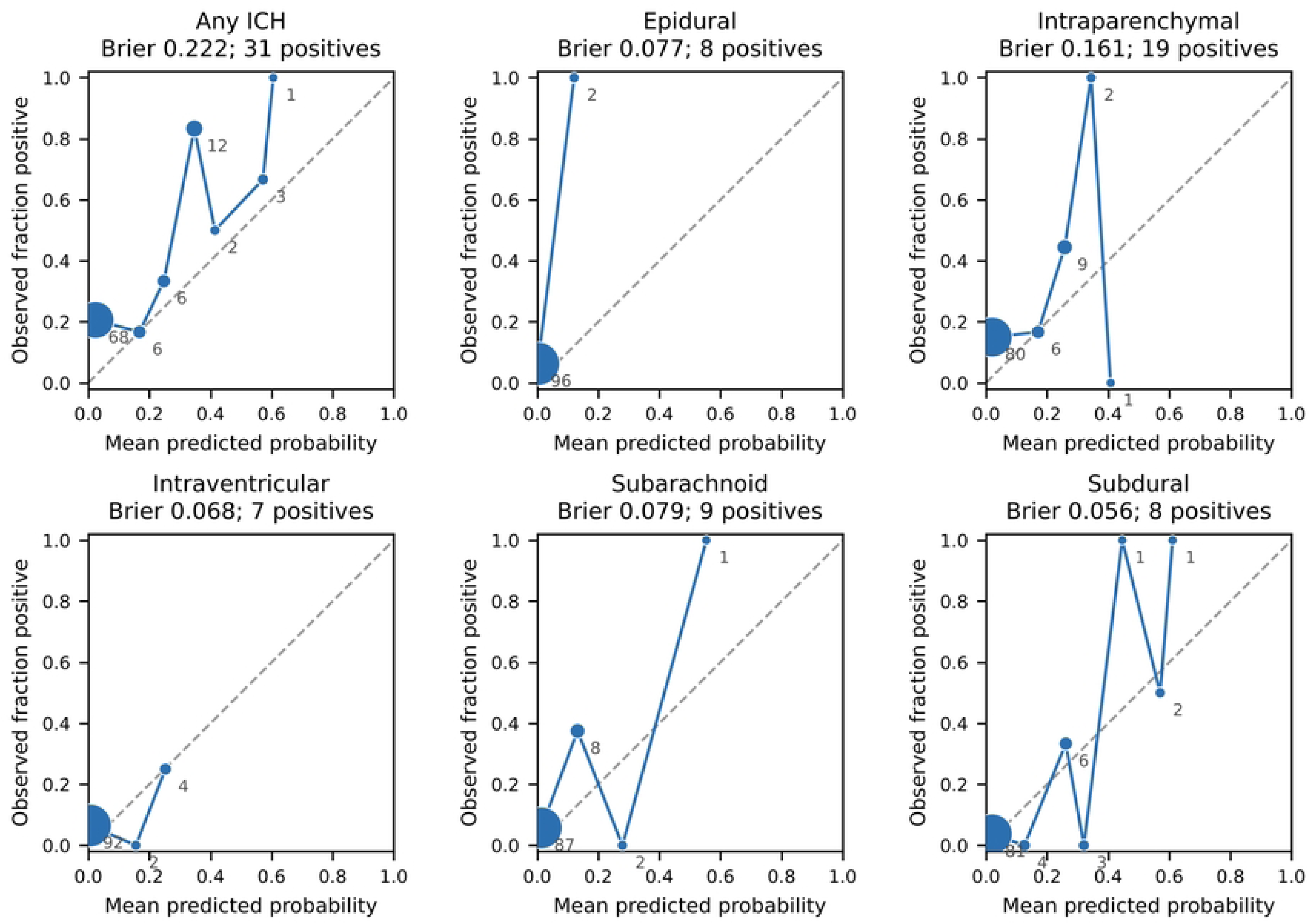
Reliability diagrams for the six classes on the test split (10 bins). Points show observed frequency against mean predicted probability; the diagonal marks perfect calibration. Marker size and labels give the number of studies in each bin.

Intercepts and slopes for all six classes are in S2 Table. Only subdural was compatible with good calibration (intercept 0.22, −0.63 to 1.06; slope 0.89, 0.35–1.44), and with 8 positives that estimate is imprecise.

The pre-specified withdrawal criteria for alerts were a false-positive rate above 15% or a PPV below 30%. All four calibrated classes exceeded the false-positive limit (any ICH 19.4%, intraparenchymal 26.6%, subdural 36.7%, subarachnoid 43.8%). Subarachnoid and subdural also fell below the PPV floor. In a post hoc analysis not in the protocol, thresholds chosen on the calibration split to cap the false-positive rate at 15% met both criteria on the test split for all four classes, at sensitivities of 17 of 31 (any ICH), 7 of 19 (intraparenchymal), 2 of 9 (subarachnoid) and 5 of 8 (subdural) (Table 6). These criteria were met on point estimates only: no class had 95% CIs within both limits (for example, any-ICH false-positive rate 6.0–22.4% and subarachnoid PPV 0–75%).

### Exploratory JPEG recompression analysis

Reproducing the training image format did not improve discrimination on the calibration split. Any-ICH AUC was 0.666 with JPEG preprocessing against 0.685 with the protocol pipeline: a paired difference of −0.019 (95% CI −0.055 to +0.015), which excludes an improvement larger than about 0.015. Differences for intraparenchymal (+0.008), subarachnoid (−0.021) and subdural (−0.008) haemorrhage were also small, with CIs including zero. Study-level scores from the two pipelines were highly correlated (Spearman ρ 0.90–0.95 across classes).

### Grad-CAM plausibility

Heatmaps were generated for 145 positive test-split predictions across 55 studies (any ICH 30, subarachnoid 45, subdural 40, intraparenchymal 30; 435 images). Each radiologist rated 144, leaving one different prediction unrated, so 143 paired ratings were available (Table 5).

**Table 5.** Grad-CAM plausibility ratings by two blinded radiologists (test split)

| **Subtype** | **Predictions (TP / FP)** | **DM: plausible / partial / implausible** | **VM: plausible / partial / implausible** | **Both plausible** | **Exact agreement** | **Weighted κ (95% CI)** |
|---|---|---|---|---|---|---|
| Any ICH | 30 (17 / 13) | 22 / 8 / 0 | 22 / 6 / 2 | 20 / 30 (67%) | 80% | 0.56 (0.27–0.81) |
| Intraparenchymal | 30 (9 / 21) | 17 / 5 / 8 | 21 / 6 / 3 | 15 / 30 (50%) | 63% | 0.36 (0.09–0.66) |
| Subarachnoid | 45 (6 / 39) | 8 / 4 / 33 | 14 / 11 / 19* | 7 / 44 (16%) | 61% | 0.41 (0.18–0.63) |
| Subdural | 40 (7 / 33) | 3 / 7 / 29* | 12 / 16 / 12 | 1 / 39 (3%) | 38% | 0.16 (0.04–0.31) |
| All | 145 (39 / 106) | 50 / 24 / 70 | 69 / 39 / 36 | 43 / 143 (30%) | 59% | 0.46 (0.34–0.58) |

TP / FP: true- and false-positive predictions against the reference standard (raters were blinded to these). Epidural and intraventricular had no positive predictions. \*One prediction unrated by that rater; agreement statistics use the 143 predictions rated by both. κ is linearly weighted; 95% CIs from 2,000 bootstrap resamples of whole studies (seed 42).

DM rated 50 of 144 predictions plausible (35%) and VM 69 of 144 (48%). Exact agreement was 59%, and linearly weighted κ was 0.46 (95% CI 0.34–0.58, resampling whole studies); unweighted κ was 0.39. Disagreements were mostly one-directional: DM gave the lower rating in 48 of 58 discordant pairs.

Plausibility differed sharply by class. Both raters rated 20 of 30 any-ICH heatmaps (67%) and 15 of 30 intraparenchymal heatmaps (50%) plausible. For subarachnoid that fell to 7 of 44 (16%), and for subdural to 1 of 39 (3%). Agreement was lowest for subdural (weighted κ 0.16, 95% CI 0.04–0.31).

Heatmaps were more often plausible when the prediction was correct: both raters agreed on plausible for 18 of 39 true-positive predictions (46%), against 25 of 104 rated false positives (24%; both unrated predictions were false positives). Among true positives alone, both raters judged 10 of 17 any-ICH, 6 of 9 intraparenchymal, 2 of 6 subarachnoid and 0 of 7 subdural heatmaps plausible. They also agreed on plausible for 10 of 13 any-ICH false positives.

Representative examples are shown in Fig 3.

**Fig 3.**
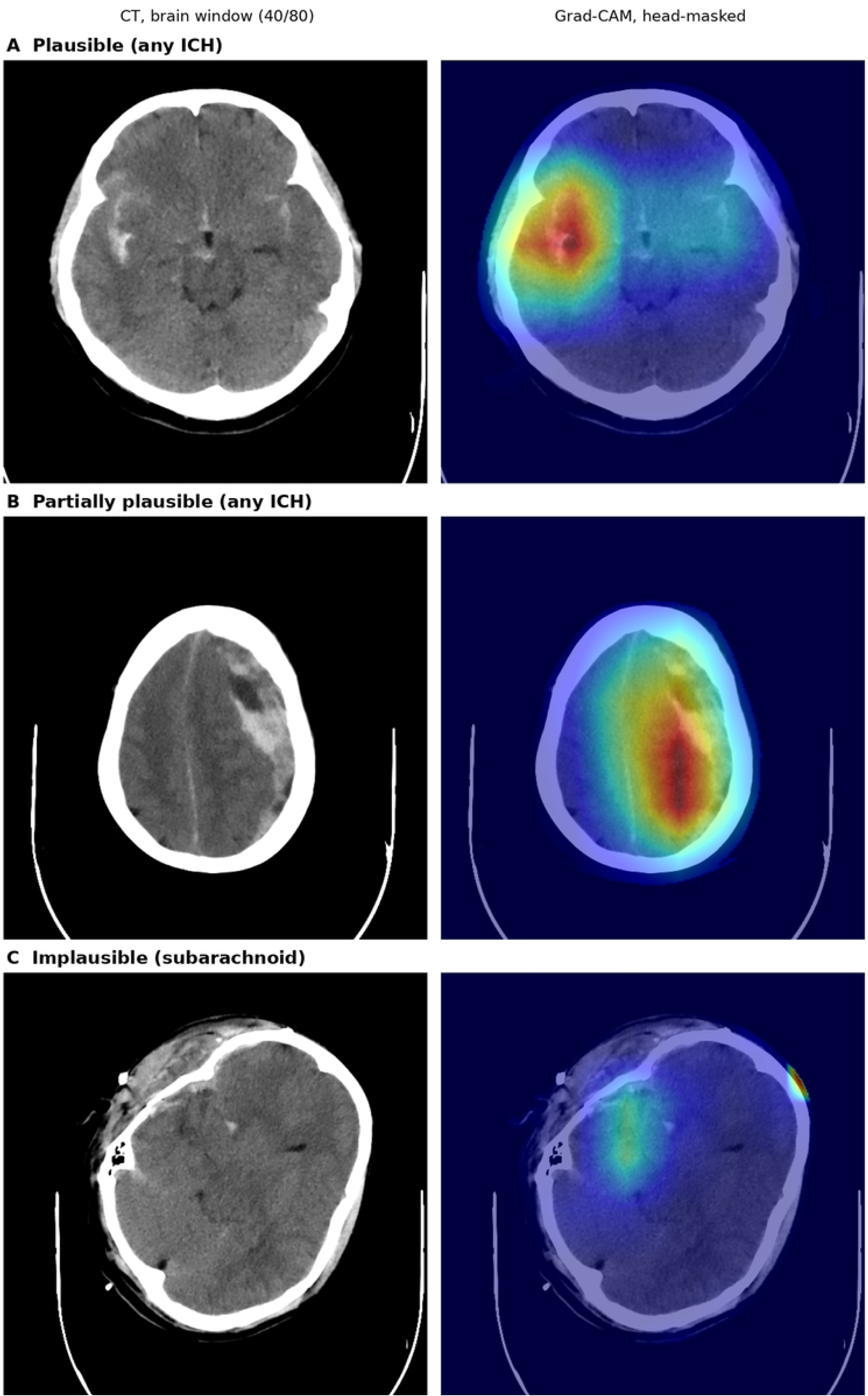
Grad-CAM examples from the test split. Each row shows the unannotated brain-window slice (left) and the head-masked heatmap (right) for a true-positive prediction that both radiologists rated (A) plausible, any ICH, model probability 0.58; (B) partially plausible, any ICH, 0.58; and (C) implausible, subarachnoid haemorrhage, 0.11. For each rating, the example is the agreed true-positive prediction with the highest probability, at image rank 1.

## Discussion

### Principal findings

On prospective emergency head CT at PAHS, an RSNA-trained EfficientNet-B4 model detected any ICH with an AUC of 0.68, below its CQ500 any-ICH AUC (0.73) and well below its any-ICH AUC on the RSNA internal test data (0.98, slice level). Local Youden threshold selection did not rescue it. Unexplained drops in accuracy at a new site have also been reported for commercial ICH software [21], although prospective evaluations of commercial tools in high-income centres have reported an AUC of about 0.95 [22] and accuracy comparable to published figures [23].

At the calibrated threshold, sensitivity for any ICH was 55% and NPV 79%. For a tool meant to flag haemorrhage for prioritised review, that is too low, and every calibrated class failed our own pre-specified governance criteria. Subdural haemorrhage stood apart on discrimination, with an AUC of 0.87, a sensitivity of 88% and an NPV of 98%, although it too failed the governance criteria.

### Why threshold calibration was not enough

Choosing a local threshold changes the operating point but cannot improve discrimination or correct miscalibrated probabilities. Here discrimination itself was degraded: four of six AUC confidence intervals included 0.5. Current guidance on external validation recommends recalibration before model revision [24]; we did not recalibrate probabilities, but our data show that threshold selection alone cannot compensate for weak discrimination.

Youden’s index weights missed haemorrhage and false alerts equally and does not enforce the 15% false-positive limit, so the governance failures partly reflect that choice. In a post hoc analysis, we chose thresholds on the calibration split that kept the false-positive rate at or below 15% (Table 6). On the test split these met both governance criteria for all four classes, but only on point estimates; no class had confidence intervals inside both limits. The cost was sensitivity. For any ICH it stayed at 17 of 31 (55%), with 9 false alerts instead of 13 (13.4%; PPV 0.65), and for the subtypes it was 7 of 19 (intraparenchymal), 2 of 9 (subarachnoid) and 5 of 8 (subdural). No threshold made the model fit for ruling out haemorrhage. Our criteria set no minimum sensitivity, and that was a gap. Alert criteria should include one, and thresholds should be chosen to meet them, not by Youden’s index.

**Table 6.** Post hoc thresholds capping the calibration-split false-positive rate at 15%, applied once to the test split (n = 98)

| **Subtype** | **Threshold** | **TP / FP / FN / TN** | **Sensitivity (95% CI)** | **Specificity (95% CI)** | **FPR (95% CI)** | **PPV (95% CI)** | **NPV (95% CI)** |
|---|---|---|---|---|---|---|---|
| Any ICH | 0.191 | 17 / 9 / 14 / 58 | 0.548 (0.355–0.710) | 0.866 (0.776–0.940) | 0.134 (0.060–0.224) | 0.654 (0.500–0.818) | 0.806 (0.744–0.871) |
| Intraparenchymal | 0.124 | 7 / 10 / 12 / 69 | 0.368 (0.158–0.579) | 0.873 (0.797–0.937) | 0.127 (0.063–0.203) | 0.412 (0.214–0.636) | 0.852 (0.810–0.899) |
| Subarachnoid | 0.135 | 2 / 4 / 7 / 85 | 0.222 (0.000–0.556) | 0.955 (0.910–0.989) | 0.045 (0.011–0.090) | 0.333 (0.000–0.750) | 0.924 (0.903–0.954) |
| Subdural | 0.170 | 5 / 8 / 3 / 82 | 0.625 (0.250–1.000) | 0.911 (0.856–0.967) | 0.089 (0.033–0.144) | 0.385 (0.200–0.625) | 0.965 (0.933–1.000) |

Post hoc and exploratory; not in the protocol. Each threshold is the smallest value giving a false-positive rate of 15% or less on the calibration split; a study is positive if its probability exceeds it. 95% CIs from 2,000 stratified bootstrap resamples of the test split (seed 42). FPR: false-positive rate.

Several differences between the RSNA and PAHS data may contribute. They include the scanner and reconstruction kernel, the single 5 mm series and the case mix: 60% of presentations were spontaneous, and 56% of positive studies had more than one subtype. ICH was present in 32% of studies here and 43% of CQ500 studies [8]; RSNA prevalence (14%) was counted per slice, so it is not directly comparable. Image format also differed. The model was trained on 8-bit JPEG-compressed windows, while we deliberately ran inference on full-precision DICOM, and we do not know whether the model relied on compression-related features. Our exploratory recompression analysis argues against format as the main cause, because reproducing the JPEG training format did not improve any-ICH AUC (paired difference −0.019, 95% CI −0.055 to +0.015). That leaves scanner, protocol, population and case mix. This design cannot separate them, and only local data can address them.

Averaging over all slices may also dilute focal haemorrhage across 30–65 slices, although we did not test this directly. It compressed the probabilities so far that no study reached the 0.5 default for epidural or intraventricular haemorrhage, so the pre-specified fallback for sparse subtypes guaranteed zero sensitivity for them. Max or top-k pooling might keep more of the signal from the same slice classifier. We left that question for a future pre-registered study, so as not to redesign the model post hoc on this dataset.

### The subdural signal

Subdural haemorrhage had the highest observed test AUC of any subtype and is clinically important, but the finding is exploratory. It rests on 8 test positives (95% CI 0.735–0.972). On the calibration split, with 15 positives, its AUC was only 0.649, slightly below its CQ500 value of 0.676. It was the only class whose test-split difference from CQ500 excluded zero, but that was one of six unadjusted comparisons, and a Bonferroni-adjusted interval (99.2%, about −0.03 to +0.39) included zero. Chance may explain part of the result. At its Youden threshold the model raised 33 false alerts for 7 true ones, so subdural haemorrhage is a subtype to re-examine in a larger independent cohort, not an established use case.

### What the heatmaps showed

Heatmaps were judged plausible mainly for any-ICH and intraparenchymal predictions, and rarely for subdural or subarachnoid ones. Two factors likely contribute. First, the low calibrated thresholds for these classes produced mostly false-positive predictions (33 of 40 subdural, 39 of 45 subarachnoid), whose heatmaps cannot lie on a haemorrhage the report did not describe, although without an independent re-read some may have been unreported findings. Second, Grad-CAM from EfficientNet-B4’s final layer forms an 8 × 8 grid at a 256-pixel input, too coarse to outline thin extra-axial or sulcal blood.

The mismatch was clearest for subdural haemorrhage. The best-discriminating class had almost no plausible heatmaps, and none among its seven true positives, so its ranking signal cannot be taken as evidence that the model attends to the haematoma itself. Agreement was moderate (weighted κ 0.46), and one rater was consistently stricter, which suggests that plausibility judgements depend partly on who is reading. The rubric also counted a maximum in the expected compartment as plausible, so plausibility partly reflects anatomy, not lesion localisation; both raters rated 10 of 13 any-ICH false positives plausible. Grad-CAM should not be shown to clinicians as reassurance that the model has found the bleed.

### Lessons for local validation

We found three pipeline problems only because we checked how the model behaved on the calibration split before opening the test split. The window channels were in the wrong order, a swap inherited from an OpenCV read-and-convert step in the training code; the checkpoint format did not match our loader; and the de-identification code could not read the scanner’s file naming. Correcting the channel order alone raised the any-ICH AUC on the calibration split from 0.62 to 0.69. A Grad-CAM display artefact, a fixed activation outside the head, would also have misled the radiologists rating the heatmaps.

We suggest that local validation studies pre-specify a label-free sanity check: compare score distributions with the parent study’s, and test on a few studies from a reference dataset before calibration. Studies should also report any corrections made, as we have.

### Clinical implications

In its current form, the model should not be used to triage or rule out ICH at PAHS, even as an after-hours aid. A model that misses nearly half of haemorrhages, behind a threshold that also flags one in five normal scans, risks both missed bleeds and alert fatigue.

If the model is to be developed further, these results point towards a different slice aggregation rule or site-specific fine-tuning on local data, under a pre-registered protocol, rather than further threshold adjustment.

### Strengths and limitations

The study’s strengths are prospective, consecutive enrolment; offline inference that clinicians never saw and that had no influence on care; a locked checkpoint with recorded hashes; a sealed test split used once for the primary analysis, with pre-specified thresholds and rules, and with every later use (the constrained thresholds and the explainability ratings) labelled post hoc or exploratory; and open reporting of the pipeline corrections.

It also has clear limitations. It was small and single-centre, used one scanner and included only red-triaged patients. With 7–9 test positives per subtype, and a split stratified by any-ICH only, subtype estimates are imprecise and subtypes were divided unevenly. ICH prevalence was 32%, below the planned 40%, and the achieved AUC precision (half-width about 0.12) missed the planned 0.09. Subtype and CQ500 comparisons were not adjusted for multiplicity.

The reference standard was the clinical report, not an independent expert re-read. Perfect agreement (κ = 1.00) reflects agreement in transcribing the report, not in reading the images, so report errors would pass straight into the labels. Reporting radiologists also had clinical context that the image-only model lacked, and we could not separate that disadvantage from the model’s own limitations. Haemorrhage volume and alternative diagnoses in ICH-negative studies were not recorded.

The model was run once after enrolment closed, not in real time, so workflow effects such as alert latency were not tested. Nor was this a reader study: we did not measure effects on radiologist accuracy or turnaround time. Fairness was not assessed, because performance by age or sex was not pre-specified and would be underpowered at this sample size. In the explainability analysis, the head mask hid out-of-head activations from the raters, the rubric allowed compartment-level plausibility, and raters saw only three slices per prediction. Finally, the model came from the first author’s group, and independent reproduction of the test analysis would strengthen confidence in these results.

### Future work

Three next steps follow: a reader study measuring the effect on radiologist accuracy and reporting time; fine-tuning on a larger, multi-centre Nepali dataset, with external testing at a second site; and alternatives to slice-mean pooling, such as max or attention pooling, specified before testing.

## Conclusion

An ICH model with excellent development metrics transferred poorly to prospective emergency CT in Nepal. Local threshold calibration did not restore clinically acceptable sensitivity, even at thresholds that met the false-positive limit. A subdural signal remained, but it needs confirmation in a larger sample. Before deployment in LMIC hospitals, such models need site-level validation with sealed test data, label-free pipeline checks and pre-specified governance criteria. Changing how slice scores are combined, or fine-tuning on local data, may help more than further threshold adjustment, but that is untested.

## Data availability statement

The analysis and inference code (with its software environment), locked model checkpoint (with SHA-256 hash), thresholds file, study-level probabilities and consensus labels for all 196 studies (S1 Table) are available on Zenodo at https://doi.org/10.5281/zenodo.24586281. The de-identified CT images will be added to the same record after facial defacing. The patient-identifier mapping cannot be shared under the ethics approval and stays at PAHS.

## Acknowledgments

We thank Patan Academy of Health Sciences and the staff of its Department of Radiology and Imaging for supporting this study. We also thank the Radiological Society of North America (RSNA) for the RSNA 2019 Brain CT Hemorrhage Challenge dataset used to develop the model, and Qure.ai and the Centre for Advanced Research in Imaging, Neurosciences and Genomics (CARING), New Delhi, for making the CQ500 dataset publicly available.

## Supporting information

**S1 Checklist.** STARD 2015 checklist.

**S2 Checklist.** TRIPOD+AI checklist.

**S1 Text.** Pipeline corrections made before test-split access: channel order, checkpoint loading and de-identification, with the archived first run.

**S2 Text.** Exploratory JPEG recompression analysis: plan written before the run (SHA-256 536ac9f2…426383d), and full results by class.

**S1 Fig.** Grad-CAM head-mask construction and an example of the fixed out-of-head activation seen in unmasked maps.

**S1 Table.** Study-level probabilities, consensus labels and split assignment for all 196 studies.

**S2 Table.** Calibration-in-the-large and calibration slope, with 95% CIs, for all six classes on the test split.

## Notes

### Competing Interest Statement

The authors have declared no competing interest.

### Author Declarations

The PAHS Institutional Review Committee approved the protocol (No. drs2609252308, expedited review, 25 September 2026) and waived consent, because only de-identified data were used and there was no patient contact.

